# Spatiotemporal progression of the SARS-CoV-2 pandemic in the Netherlands revealed by wastewater surveillance

**DOI:** 10.64898/2026.12.23.26371327

**Authors:** Wouter A. Hetebrij, Jantien A. Backer, Sjors Stouten, Willemijn J. Lodder, Rudolf F.H.J. van der Beek, Erwin Nagelkerke, Michiel van Boven

## Abstract

Wastewater surveillance has become a valuable tool for monitoring infectious disease transmission as it captures pathogen circulation independently of healthcare-seeking behaviour and diagnostic testing practices. However, most studies have focused on single-site analyses or aggregated national trends, limiting insight into fine-scale spatiotemporal epidemic dynamics. We derive conditions under which growth rates of viral loads in wastewater equal the growth of the incidence of infection. We subsequently analyse more than 170,000 SARS-CoV-2 wastewater measurements from over 300 wastewater treatment plants, covering more than 99% of the Dutch population between September 2020 and July 2025. We estimate smooth local viral load trajectories and growth rates using natural splines. Despite differences in number of residents served and urbanisation levels, local growth rates exhibit striking temporal synchronisation. Superimposed on this synchronisation we observe wave-specific regional departures from the national trend, particularly during later stages of the pandemic. These regional effects may be operationally relevant, as they create time windows in which healthcare demand differs between regions and patient transfers or resource reallocation could reduce local healthcare pressure. Together, our analyses show how wastewater surveillance can reveal both national synchronisation and fine-grained local variation in SARS-CoV-2 epidemic dynamics.

## Introduction

Monitoring whether the transmission intensity of a pathogen is increasing or decreasing is a central objective of infectious disease surveillance. During the COVID-19 pandemic, the epidemic dynamics were commonly quantified using the time-varying reproduction number, *R*(*t*), estimated from reported cases, hospital admissions, or mortality data [4]. However, these indicators are affected by testing behaviour, healthcare-seeking patterns, reporting delays, and changes in surveillance systems. Wastewater surveillance provides a complementary approach by measuring pathogen concentrations in wastewater, thereby capturing infection activity at a fine spatiotemporal scale largely independently of individual testing practices and symptomatology [18, 8].

Temporal changes in wastewater viral loads can be summarised by time-dependent reproduction number *R*(*t*) and the instantaneous growth rate *r*(*t*) [9]. The reproduction number has an intuitive appeal as the average number of secondary infections per infected individual. However, it does not specify the speed of epidemic growth, as the same reproduction number can correspond to different growth rates depending on the so-called generation interval distribution. Therefore, we here focus on growth rates, defined as the rate of change in the logarithm of the viral load. This quantity can be estimated directly from wastewater time series without specifying a generation interval distribution or reconstructing infection incidence. Positive values indicate increasing viral loads and negative values indicate decreasing viral loads. Because growth rates provide relative changes rather than absolute viral loads, they are less sensitive to systematic differences between wastewater treatment plants, and are ideally suited to compare local epidemic dynamics.

The Netherlands provides a unique setting for such analyses. More than 300 wastewater treatment plant catchments togehter cover over 99% of the Dutch population, enabling wastewater dynamics to be monitored at fine spatial scales across the country. This dense coverage makes it possible to quantify local variation in epidemic growth and to assess the extent to which local epidemics progress synchronously.

Local epidemic trajectories need not be fully synchronised. In fact, differences in the timing of pathogen introduction, population composition, and contact patterns could generate spatial variation in epidemic dynamics. Conversely, increasing mobility, seasonal forcing, nationwide public-health interventions could increase spatial coherence.

Here, we analyse SARS-CoV-2 wastewater measurements collected from Dutch wastewater treatment plant catchments between late 2020 and mid-2025. Using natural cubic splines, we estimate smoothed local viral-load trajectories and their instantaneous growth rates. We examine the temporal coherence of growth and decline across catchments, quantify wave-specific variation in the timing of local transitions from decreasing to increasing viral loads, and investigate whether departures from the national trajectory show consistent spatial structure.

## Methods

### Incidence versus growth rates in wastewater

Let *I*(*t*) denote infection incidence and *W*(*t*) the wastewater viral load at time *t*. We assume that wastewater viral loads arise from a convolution of infection incidence with a time-invariant shedding kernel *z*(*a*): 

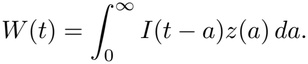

Suppose that incidence is exponential over the range of infection times contributing to *W* (*t*),

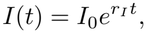

where *r*_*I*_ is the incidence-based epidemic growth rate. Substitution gives

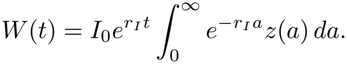

Because the integral does not depend on *t*, wastewater viral loads and infection incidence have the same exponential growth rate:

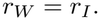

Hence, under exponential epidemic increase and a time-invariant shedding kernel, wastewater viral loads and infection incidence have the same growth rate. Under these conditions, incidence growth rates can be estimated from wastewater trajectories without deconvolving the shedding process. This equivalence may fail when growth rates change substantially over the shedding-delay window, shedding profiles vary over time, or wastewater measurements aggregate asynchronous local epidemics. Note that in the above the time-invariant shedding kernel is an assumption for the theoretical result, and that it is not used when fitting wastewater trajectories to the data.

### Growth rate equivalence under proportional kernels

For general epidemic trajectories, incidence- and wastewater-derived growth rates need not cross zero simultaneously. If we denote the time-varying reproduction number by *R*(*t*), the time-varying generation interval distribution by *g*(*a, t*), and let

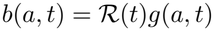

denote the reproduction kernel, it follows that

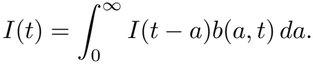

Likewise,

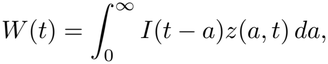

where *z*(*a, t*) is the shedding kernel. Because these kernels generally weight past infections differently, threshold crossings in wastewater may differ from those in incidence.

A special case arises when the shedding kernel is proportional to the reproduction kernel, i.e.

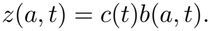

It then follows that

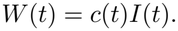

If we now define the instantaneous growth rates as

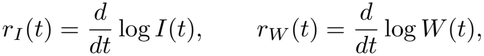

we obtain after differentiation of the above equation for *W* (*t*)

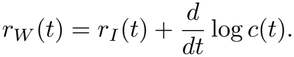

If *c*(*t*) is constant, then the growth rates are identical, i.e.

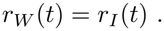

Hence, proportionality of the shedding and reproduction kernels is sufficient for equality of growth rates without requiring exponential epidemic growth. Note, however, that this is a somewhat restrictive condition, as the reproduction kernel includes changes in transmission through *R*(*t*), whereas shedding need not change in parallel. However, if we make the more biologically plausible assumption that the wastewater kernel and generation interval distribution have the same shape [6], so that *z*(*a, t*) = *constant × g*(*a, t*), we obtain

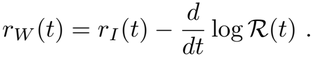

This implies that if changes in the time-varying reproduction number are slow, we find again that growth rates are approximately equal. Here it should be realised that the generation interval distribution itself is a quantity that can be affected by the epidemic through so-called generation interval contraction [10, 2].

### Data

In the Netherlands, wastewater of over 99% of the population is treated at 313 wastewater treatment plants (WWTPs). The catchments of WWTPs (number of residents served) vary in size from approximately 1,000 to more than 800,000 inhabitants. At each WWTP, wastewater samples are collected between 1–4 times per week. Samples contain a volume of 500mL, taken from a larger 24h flow-proportional sample, and are sent to the National Institute for Public Health and the Environment (RIVM) for analysis.

At the central laboratory, RNA extraction is performed on each sample as described earlier [18]. The RNA/mL values obtained from the RT-qPCR were used to calculate per capita concentrations using the number of permanent residents and the 24h water flows into the WWTPs [18].

### Estimation of virus loads and growth rates

The latent trend of the wastewater virus load is estimated for each WWTP separately. A natural cubic spline is fitted through the log_10_-transformed wastewater data with the R-package *splines*. All splines are fitted over the entire study period of September 2020 to July 2025. The number of knots varies per WWTP between 35 and 40 depending on a goodness of fit criterion (AIC, [21]). Specifically, starting with 35 interior knots, we increased the number of equally spaced interior knots by one until AIC first failed to decrease, and retained the preceding fit. Of note, before fitting the splines, the non-detects in the data are replaced by viral loads of 1.0 *×*10^11^. This yields results similar to a hierarchical Bayesian analysis with explicit left-censoring [18].

The viral load on the national level is obtained as the mean of the (non-log-transformed) latent trend of the WWTPs weighted by the number of inhabitants. Data from four WWTPs were excluded during prolonged periods without measurements. These are Blaricum (between 2024-04-03 and 2024-08-06), Bolsward (between 2023-09-29 and 2024-01-26), Heemstede (between 2025-04-01 and 2025-06-30), and Ursem (between 2024-08-22 and 2024-12-04).

Growth rates are obtained by computing the derivative of the log-transformed spline fit on the WWTP and national levels. A local transition point is associated with a national transition point marking the start of an epidemic wave if the local transition point lies between the peak of the previous and current epidemic wave. In case there are multiple transition points of a WWTP associated with the same national transition point, the last local transition point is considered in the analyses.

## Results

### Reconstruction of wastewater trajectories

We first assess whether the spline model captures the main temporal patterns in SARS-CoV-2 wastewater virus loads across the Dutch WWTPs. Building on earlier analyses of the Dutch national wastewater programme and its relationship with hospital admissions [18, 8], we estimate local virus loads with natural splines. Figure 1 shows the data and fitted trajectories for three selected WWTPs. The fitted trajectories closely follow the observed data, as in our earlier studies. In the following, all estimates of growth rates and transition times are derived from these fitted trajectories.

**Figure 1.**
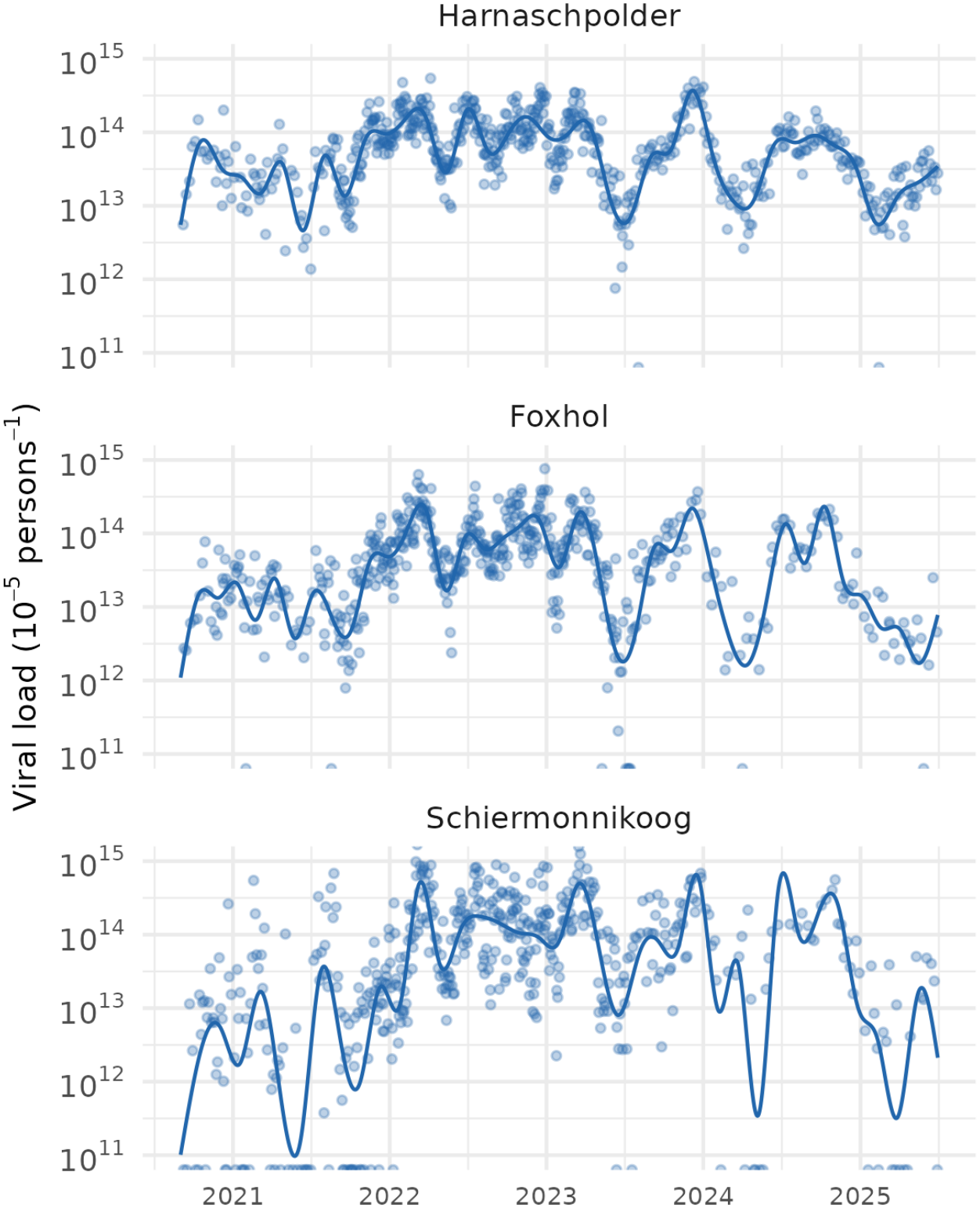
SARS-CoV-2 virus load measurements for the largest, median-sized, and smallest WWTPs (dots), with fitted trajectories (lines).

Next, the estimated local trajectories are used to classify each WWTP as being in a phase of increasing or decreasing virus load at each time point. Figure 2 summarises the results by showing the fraction of WWTPs with a positive estimated growth rate for 13 epidemic waves. The fraction with positive growth varies strongly over time, with successive periods in which more than 90% of WWTPs show increasing virus loads followed by periods in which virus loads are decreasing in almost all WWTPs. Peaks in this fraction therefore identify periods of widespread epidemic increase, whereas troughs identify periods of widespread epidemic decline. Interestingly, although epidemic peaks and troughs are generally clearly delineated, the width of the timing of national upswings and downturns has changed over time. In the earlier waves (until mid 2022), transitions between widespread growth and widespread decline were relatively narrow, with the fraction of WWTPs showing positive growth rising and falling rapidly in at most a couple of weeks. In later waves, these transitions were broader and more gradual, suggesting less tightly synchronised local epidemic dynamics.

**Figure 2.**
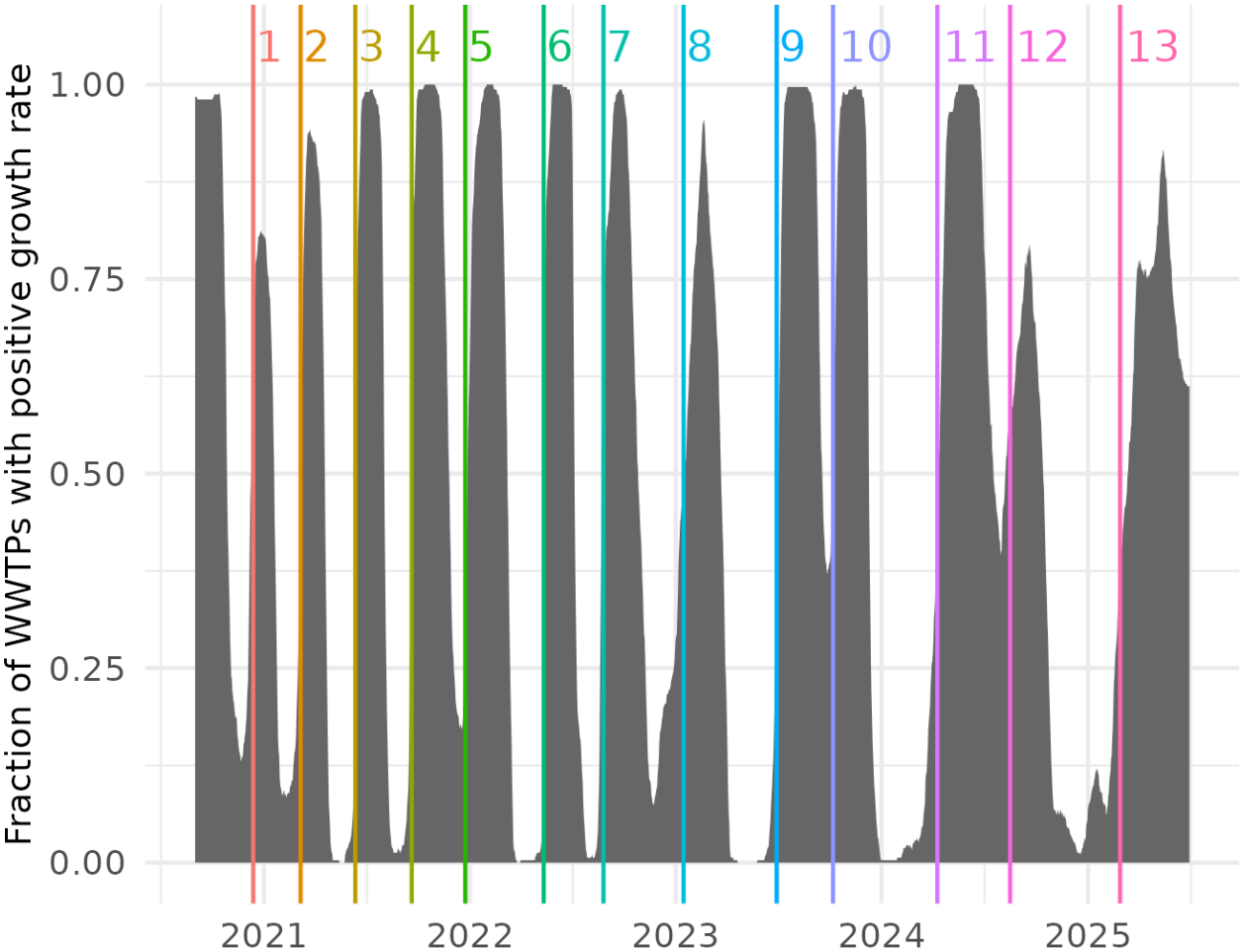
Fraction of WWTPs with positive estimated SARS-CoV-2 growth rate. The coloured vertical lines show the national change points.

### Synchronisation of local epidemics

Figure 3 shows the estimated growth rates over time for each of the 313 WWTPs. Each row represents one WWTP, ordered from north (top) to south (bottom), so that vertical bands indicate periods of growth or decline across the country. The figure shows a striking degree of synchronisation, as most epidemic waves appear as near-vertical red bands, corresponding to simultaneous increases in virus load across WWTPs, followed by near-vertical blue bands corresponding to widespread decline. This indicates that, despite substantial local heterogeneity in measured virus loads, the timing of epidemic expansion and contraction was often highly synchronised.

**Figure 3.**
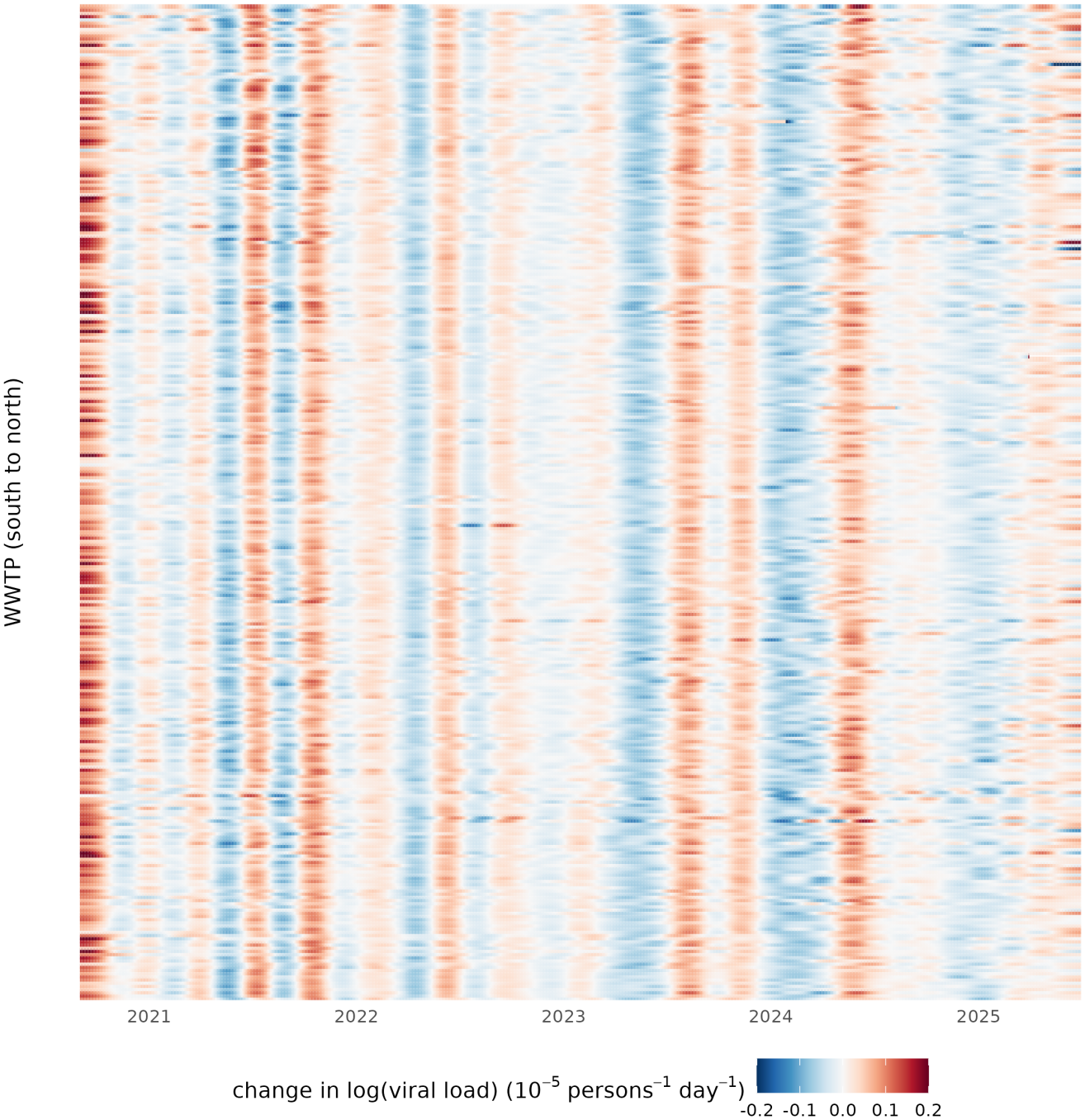
Overview of estimated SARS-CoV-2 local growth rates by WWTP. Each row represents one WWTP, ordered from north (top) to south (bottom). Red indicates increasing virus load and blue indicates decreasing virus load, based on the estimated growth rates of the virus loads.

At the same time, Figure 3 also reveals changes in the spatiotemporal dynamics. In the first part of the study period, transitions from growth to decline, and vice versa, were relatively narrow in time and extended almost simultaneously over the full north–south ordering. Later in the study period, the transitions broadened and are less sharply delineated, with more prolonged mixtures of positive and negative local growth. This suggests that the national epidemic has become less tightly synchronised over time, with local epidemics entering phases of expansion and decline over wider time windows.

### Spatiotemporal timing of epidemic transitions

To further investigate the synchronisation of local epidemics, we examined the timing of transitions within epidemic waves. For each wave except wave 13, we identified the time at which each WWTP crossed from negative to positive growth and summarised these transition times as distributions and spatial maps (Figures 4–5). We excluded wave 13 because one-third of the WWTPs had two or more wave onsets between the peak of wave 12 and the end of the study period, precluding unambiguous identification of a single transition time. These analyses show how tightly local epidemics moved through the same phase and whether early or late transitions were spatially clustered.

**Figure 4.**
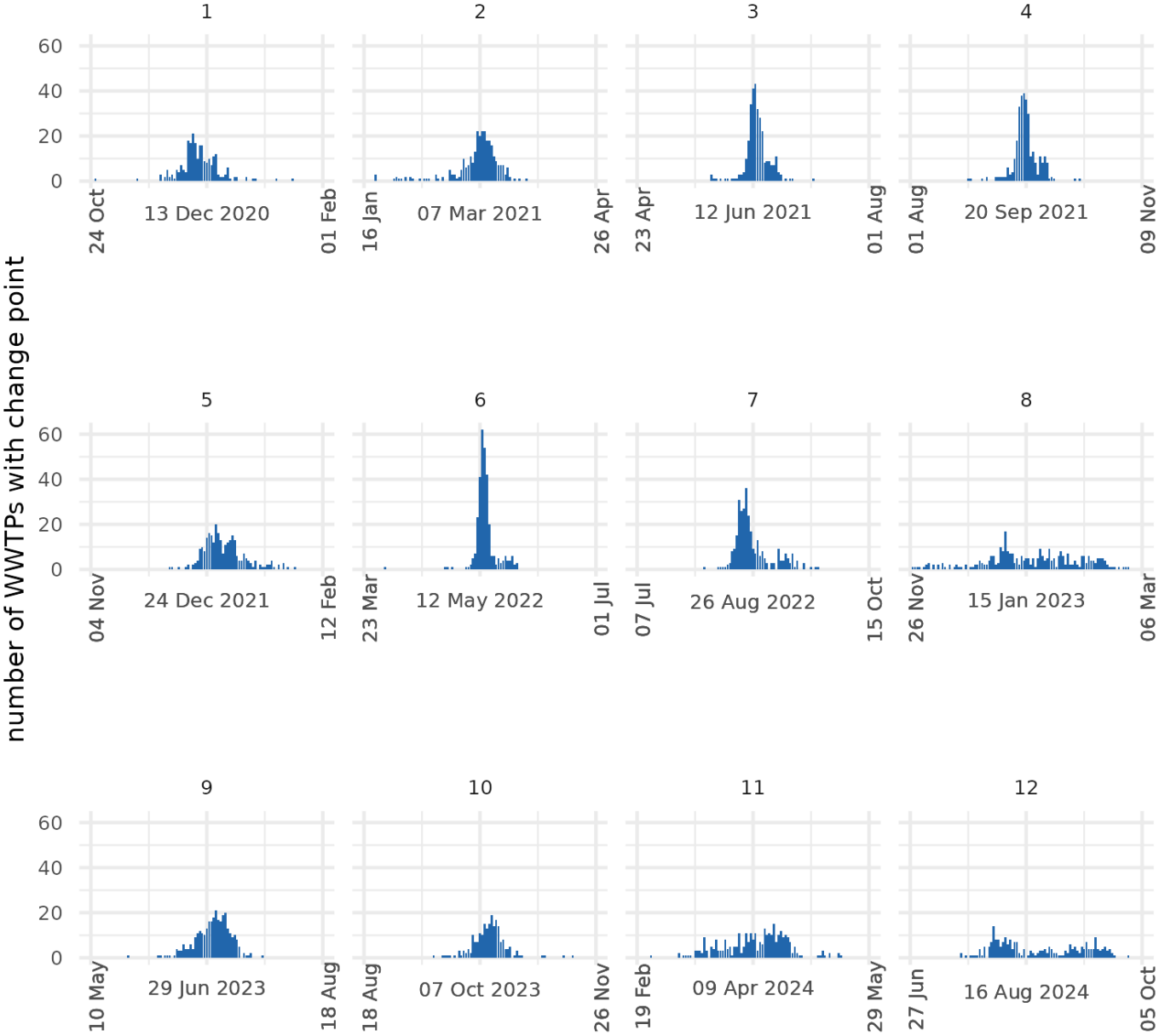
Wave-specific distributions of estimated SARS-CoV-2 local epidemic transition times. For each epidemic wave, the histogram shows the number of WWTPs crossing the zero-growth threshold on each date, based on the estimated local growth rates. Narrow distributions indicate highly synchronised transitions across WWTPs, whereas broader distributions indicate greater heterogeneity in the timing of local epidemic onset. The x-axis spans 100 days in each panel, centred around the national change point.

The transition-time distributions show substantial variation between waves. In several early waves, most WWTPs crossed the zero-growth threshold within a relatively short time interval of less than a month, indicating a high degree of national synchronisation. Later waves generally showed broader transition distributions, with local transitions spread over a longer period of up to two months. This is consistent with the heat map in Figure 3, where later waves appear less sharply delineated and show more prolonged mixtures of positive and negative local growth rates.

The spatial maps add further detail to these patterns. Some waves showed little spatial structure. For instance, wave 6 in May 2022 during the BA.2 to BA.4/BA.5 transition was highly synchronised. By contrast, wave 8 in mid-January 2023 during widespread BQ.1 circulation, showed a pronounced spatiotemporal pattern. In this wave, the transition into positive growth occurred first in the east and south-east of the Netherlands, whereas WWTPs in the north and south-west crossed the zero-growth threshold 30-40 days later. Thus, although early waves were highly synchronised, there was substantial spatiotemporal structuring in later waves. Finally, we found no WWTPs or regions that consistently preceded others across successive waves (Figures 3 and 5).

**Figure 5.**
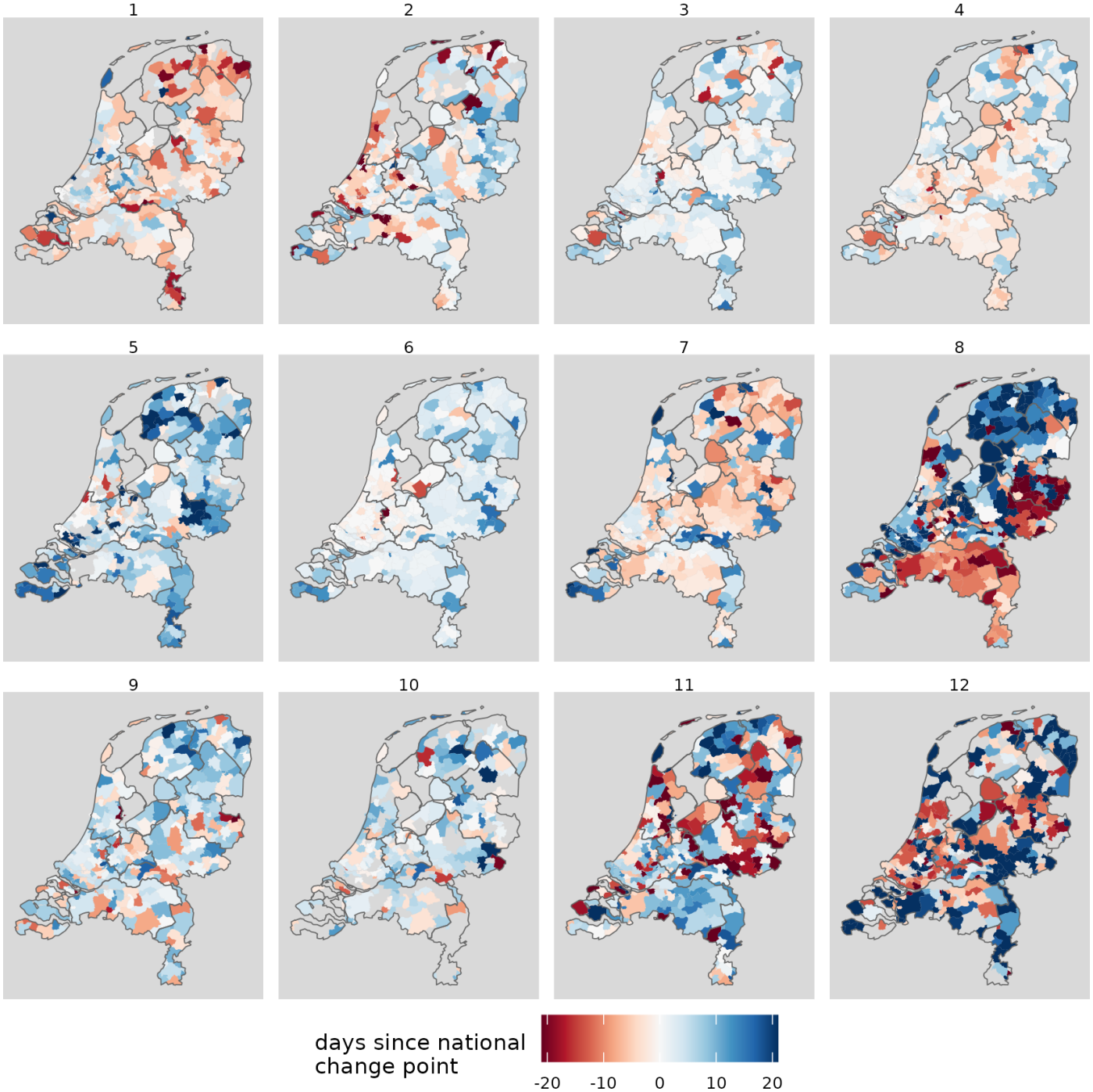
Spatial distribution of local SARS-CoV-2 epidemic transition times by wave. Areas represent catchments of WWTPs, and colours indicate the relative timing of the zero-growth crossing, with earlier (red) and later (blue) transitions shown relative to the national transition period. Spatial clustering of colours indicates regional differences in the timing of local epidemic transitions.

## Discussion

Using more than 170,000 SARS-CoV-2 wastewater measurements from over 300 wastewater treatment plants, we reconstructed the local epidemic growth and decline across the Netherlands at high spatial and temporal resolution over the pandemic and postpandemic periods. To our knowledge, our study is the first to characterise the distribution of wastewater-derived growth rates across an entire national surveillance network over multiple epidemic waves. The main finding is a high degree of synchronisation. Despite substantial differences in catchment size, population density, and urbanisation, periods of epidemic growth and decline occurred largely simultaneously throughout the country. This is most clear in the repeated national switches between positive and negative growth rates and in the coherent vertical bands of local growth and decline across wastewater treatment plants (Figure 3).

Synchronisation is plausible in a small and highly connected country such as the Netherlands, but it is not inevitable. Spatial epidemic models predict that population density, mobility, and contact structures can generate substantial geographical differences during early epidemic spread [16, 17]. Our findings suggest that forces operating across large parts of the country were usually strong enough to align the timing of SARS-CoV-2 upswings and downturns. Of course, this does not imply that virus loads or disease burden were equal across regions.

Nevertheless, this synchronisation was not constant over time. In the early waves, transitions between epidemic growth and decline were relatively sharply defined, with most wastewater treatment plants crossing the zero-growth threshold within a short time window. In the later waves, transition times were less homogeneous, and local epidemics more often entered phases of growth or decline at different times and at different locations. For instance, in wave 8 the transition to positive growth occurred 30-40 days earlier in the east and south-east of the Netherlands than in the north and south-west. This broader temporal spread is consistent with decreasing overall transmissibility. As population immunity has accumulated, transmission intensity has decreased, and local differences in immunity and demography may have become more visible in growth rates in wastewater.

An important finding is the absence of fixed leading regions or recurrent hotspots. Specifically, we did not find wastewater treatment plants or regions that consistently preceded the rest of the country across successive waves. This is relevant because both empirical and modelling studies of respiratory viruses have identified spatial hierarchies, travelling waves, or consistent source regions. For instance, for influenza, it has been shown that yearly epidemics are spatiotemporally structured across the United States [19, 3]. Likewise, clear spatial gradients in epidemic timing have also been observed for RSV across the United States [15]. For SARS-CoV-2 in the Netherlands, analyses have shown that early spread and variant introductions could be regionally asymmetric, including local amplification in early waves, and more rapid early circulation of Alpha and Delta in populous and internationally connected regions [13, 5]. Our results are compatible with these studies, but also add that spatial structure did not translate into a stable hierarchy of local growth rates in wastewater across the full pandemic period.

Our analysis shows the value of considering epidemic growth rates alongside absolute wastewater virus loads. Absolute loads can vary between wastewater treatment plants because of differences in catchment size, dilution, sampling, population composition, and other factors [4]. Growth rates are likely to be less sensitive to these differences, making them better suited when comparing local epidemic dynamics. They also indicate directly whether the local wastewater signal is increasing or decreasing, without requiring the assumptions about generation intervals needed to estimate reproduction numbers [7, 20, 22]. It is known that, under certain conditions, growth rates can be linked to reproduction numbers through the Euler–Lotka equation [22, 7], but we would like to reiterate that the timing of the zero-growth threshold is itself a highly informative quantity.

Several limitations deserve attention. First, the transition-time distributions are based on the fitted trajectories and do not propagate uncertainty in the spline estimates. Individual crossing dates, particularly when growth rates remain close to zero, should therefore not be interpreted as exact. Estimated growth rates and threshold-crossing times depend on smoothing choices, and uncertainty is larger when virus loads are low. Second, wastewater viral loads reflect shedding-weighted infections rather than infection incidence directly. Changes in variant-specific shedding, host immunity, age distribution, or infection severity could therefore affect growth rates in wastewater independently of transmission. Finally, our analyses give description of spatiotemporal patterns in wastewater data but do not identify the mechanisms underlying synchronisation or regional asynchrony. These may include factors such as mobility, local immunity, behavioural differences, or variant circulation.

The relation between the shedding kernel and the generation interval distribution matters for the interpretation of wastewater growth rates. Some similarity is plausible, as both shedding and infectiousness depend on viral replication. However, faecal shedding sometimes continues after clearance of the respiratory infection [11], while contact behaviour and isolation can alter the timing of transmission without changing shedding [14]. Proportionality is therefore a simplifying assumption. Our results show that a stable shedding kernel preserves the incidence growth rate during sustained exponential growth or decline, whether or not it is proportional to the generation interval distribution. Around epidemic turning points, wastewater and incidence growth rates may differ and cross zero at different times.

Overall, our study has revealed that SARS-CoV-2 epidemic upswings and downturns were typically highly synchronised in the Netherlands. Within this overall high degree of synchronisation, we observed wave-specific regional departures from the national trajectory. This is potentially important for surveillance and healthcare planning. Since growth rates in wastewater are indicative of regional healthcare demand [8], strong synchronisation would imply that free hospital capacity, and in particular intensive-care capacity, is likely to rise and fall over broadly similar periods across the country, leaving limited opportunity to redistribute patients between regions. This may be particularly relevant in the Netherlands, where intensive-care capacity is low compared with neighbouring and other high-income countries [12]. For instance, even though intensive care bed definitions differ between countries, recent data report approximately 6 adult intensive care beds per 100,000 in the Netherlands, compared with 17 in Belgium and 28 in Germany. Conversely, during less synchronised waves, regional growth rates in wastewater may identify where healthcare demand is likely to increase earlier or later, providing time to coordinate patient transfers, balance regional loads, or expand capacity [8, 1]. Integrating epidemic growth rates with regional capacity data could therefore strengthen early warning and preparedness for future epidemics or pandemics. The value of such adaptive healthcare planning will vary between pathogens, with slower spreading pathogens and greater regional differences in timing providing more opportunities for transfers and capacity increases. Importantly, whether such practices are feasible will also depend on factors such as sampling frequency and laboratory turnaround times, and the speed with which results become available.

## Data Availability

All data are available online at https://data.rivm.nl/meta/srv/dut/catalog.search#/metadata/a2960b68-9d3f-4dc3-9485-600570cd52b9
All code will be made available at https://github.com/rivm-syso

## Ethic

No ethical approval was required for this study, as it does not contain any information that can be traced to individual persons.

## Data Accessibility

All data, or links to the underlying data sources, together with all scripts used in the analyses, will be made available from the online repository at https://github.com/rivm-syso/SARS-CoV-2_local_growth_wastewater.

## Authors’ Contributions

WH, JB, and MvB conceived the study and performed the analyses. All authors interpreted the results. MvB wrote the first draft of the manuscript. All authors contributed to writing.

## Acknowledgements

The authors thank Elisa Benincà, Harold van den Berg, Rianne van Gageldonk-Lafeber, Susan van den Hof for critically reading the manuscript.

## Disclaimer

The views expressed in this article are those of the authors and do not necessarily reflect those of the Dutch Ministry of Health, Welfare and Sport.

